# Dynamic evacuation reveals distinct temporal and mechanical mechanisms of defecatory failure

**DOI:** 10.64898/2026.12.12.26370317

**Authors:** Niels Broager Gregersen, Hans Gregersen

**Author notes:** Corresponding author and Guarantor of the article: Hans Gregersen, MD, PhD, MPM, Professor, GIOME, Calmi, 11107 Roselle St., San Diego, CA 62121, USA.

## Abstract

**Introduction:** Defecatory disorders involve impaired propulsion, anal relaxation, and rectoanal coordination, but conventional tests provide limited information about the timing of these events during actual evacuation.

**Methods:** Seventeen healthy participants and 40 patients with defecatory disorder underwent Fecobionics testing. We measured latencies from defecation onset to first anal relaxation, a front-to-rear pressure ratio ≤0.5, maximum rectoanal pressure gradient, and exposure of the front and rear sensors to atmospheric pressure, and the effective evacuation window. Anal relaxation was evaluated across up to 10 contractions. Patients were phenotyped by evacuation duration, maximum rear pressure (<100 vs ≥100 cmH₂O), and preserved versus impaired relaxation. A five-factor multivariable model included anal relaxation, maximum rear pressure, constipation score, age, and urge volume.

**Results:** Patients had markedly prolonged evacuation latencies; first anal relaxation occurred at 29.6 seconds compared with 2.2 seconds in healthy participants. Repeated-contraction analysis demonstrated less anal relaxation in patients, particularly in those requiring ≥120 seconds for evacuation. Patients with preserved relaxation and adequate propulsion had the shortest evacuation duration, whereas those with combined low propulsion and impaired relaxation performed worst. The multivariable model explained 64.3% of the variance in log-transformed defecation duration; anal relaxation accounted for 65.2% of model-explained variance, with rear pressure ranking second.

**Discussion:** Defecatory dysfunction was characterized by abnormalities in both magnitude and temporal coordination. Impaired outlet relaxation was the dominant determinant of prolonged evacuation, with reduced propulsion providing an additional mechanism.

**Translational Impact:** Dynamic evacuation-based assessment may enable clinically relevant physiological phenotyping and provide objective targets for mechanism-directed biofeedback therapy.

**Study Highlights:** *WHAT IS CURRENT KNOWLEDGE:*

- Defecatory disorders involve impaired propulsion and disordered anal relaxation.
- Conventional testing provides limited information on temporal coordination during actual evacuation.

*WHAT IS NEW HERE:*

- Patients showed delayed anal relaxation and prolonged sequential evacuation latencies.
- Anal relaxation dominated model-explained variance; propulsive pressure ranked second.
- Combined relaxation and propulsion defects identified the most impaired mechanistic phenotype.

*TRANSLATIONAL IMPACT:*

- Dynamic phenotyping may support mechanism-directed biofeedback and objective treatment monitoring.

## Introduction

Defecatory disorders are common causes of chronic constipation and are characterized by impaired coordination of the forces required for evacuation. Normal defecation requires generation of abdominal and rectal propulsive pressure, reduction of anal outlet resistance, and appropriate temporal coupling between these events. Conventional anorectal manometry classifies abnormal evacuation according to inadequate propulsion and impaired or paradoxical anal relaxation, and Rao and colleagues described dyssynergic defecation patterns based on combinations of these abnormalities.^1^ Contemporary consensus classifications similarly recognize inadequate propulsion and disordered rectoanal coordination as major components of functional defecatory disorders.^2^

Conventional testing, however, generally emphasizes pressure magnitude during brief simulated defecatory maneuvers and provides limited information about the sequence and timing of events during actual evacuation. Abnormal manometric patterns may also occur in healthy individuals, and pressure thresholds alone do not fully explain why evacuation is rapid, prolonged, or unsuccessful.^1,2^ Defecation is inherently dynamic: propulsion must develop, outlet resistance must fall, a favorable rectoanal pressure relationship must emerge, and stool must traverse the anal canal in an appropriate temporal sequence. Delays at any of these stages may therefore represent distinct mechanisms of defecatory failure.

Fecobionics is a stool-like device that records axial pressures during evacuation. The rear sensor reflects propulsive loading behind the device (preload), whereas the front sensor reflects outlet or resistive loading (afterload). Their relationship provides an estimate of the driving pressure available for expulsion and allows propulsion and outlet relaxation to be assessed during the same defecatory event.^3,4^ The pressure-time signature also identifies sequential phases of evacuation, including onset of anal relaxation and exposure of the front and subsequently the rear sensor to atmospheric pressure.^3,5^ These features permit quantification not only of pressure magnitude but also of physiologically meaningful latencies.

We hypothesized that defecatory dysfunction reflects abnormalities in both the magnitude and temporal coordination of propulsion and outlet relaxation. The aims were to quantify anal relaxation and propulsive pressure across repeated defecatory contractions, determine their relative contributions to evacuation performance, identify mechanistic patient phenotypes, and characterize latencies from defecation onset to key events such as first anal relaxation, passage of the front and rear sensors to atmospheric pressure and the effective evacuation window (EEW).

## Methods

### Participants and study design

Patients with defecatory disorder (DD) fulfilling Rome IV criteria and healthy participants (HP) were recruited at Prince of Wales Hospital, Hong Kong.^6^ Patients with mixed symptoms of fecal incontinence and dyssynergic defecation were excluded to obtain a more homogeneous DD group.^7^ Participants were aged ≥18 years. Healthy participants were screened by interview for bowel habits, medications, previous gastrointestinal surgery, and chronic disease before laboratory testing. DD patients were required to have symptoms consistent with Rome IV criteria and abnormal anorectal manometry (ARM). Pregnancy was an exclusion criterion. Constipation severity was assessed with the Agachan constipation scoring system.^8^

The study was approved by the Joint Chinese University of Hong Kong–New Territories East Cluster Clinical Research Ethics Committee (ref. no. 2017.122), conducted in accordance with the Declaration of Helsinki, and registered at ClinicalTrials.gov (NCT03317938).

### ARM, balloon expulsion testing, and Fecobionics

High-resolution ARM was performed with Laborie or Manoscan systems (Medtronic, Dublin, Ireland) in accordance with the London protocol.^2^ Standard measures included resting and squeeze pressures, push parameters, and rectal sensation volumes. Balloon expulsion testing (BET) used a standard catheter (Mui Scientific) filled to 50 mL.

Fecobionics testing used the wired 10-cm insertable device (CQ Globalreach, Chongqing, China). The basic Fecobionics design has been described previously^4,9,10^, **Figure 1**. The device had a 10-mm outer diameter and a 9-cm bag, with pressure sensors at the front, rear, and inside the bag. Only pressure data were analyzed in the present study. With its geometry, compliance, and bag, the device approximates the consistency of Bristol stool form types 3–4.^11^

**Figure 1.**
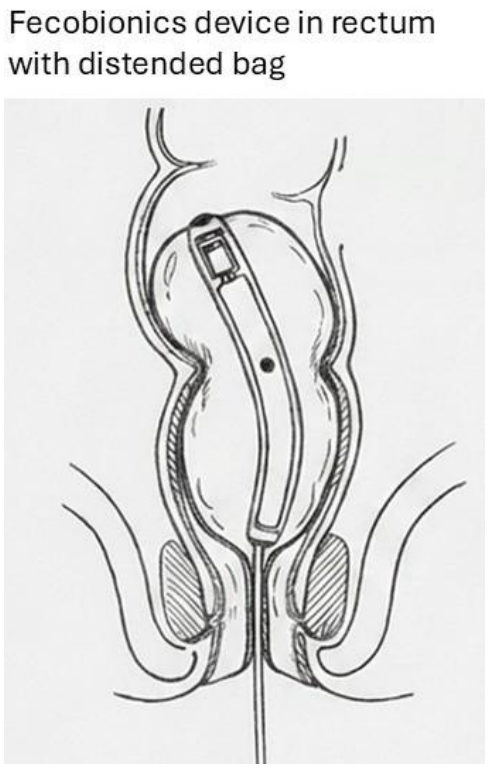
Fecobionics in the rectum after bag filling before evacuation attempt. The rear pressure sensor measures the propulsive loading behind the device, whereas the front pressure sensor measures the resistive loading at the outlet.

Before testing, participants were asked to empty the rectum; enemas were not routinely used. Digital rectal examination was performed before insertion. ARM was performed before or on the same day as Fecobionics; when both were performed on the same day, test order was randomized with at least 20 minutes between tests. Fecobionics was inserted with the participant in the left lateral position. The bag was filled with body-temperature saline until urge to defecate was reported or a maximum of 80 mL was reached. Participants then moved to a commode and attempted evacuation in privacy.

### Pressure, relaxation, and latency analysis

One investigator without a conflict of interest related to the technology performed pressure readings and statistical analyses independently. A defecatory contraction was identified by a sudden increase in rear and bag pressure. Front pressure commonly increased initially but diverged from rear pressure when outlet relaxation developed. A contraction ended when pressures returned toward baseline or when a new pressure rise began before full return to baseline.

Front pressure was treated as a functional surrogate of anal outlet resistance rather than a direct measure of anal sphincter muscle activity. For repeated-contraction plots, the maximum front pressure of each contraction was indexed to the first contraction (first contraction=100). For multivariable and phenotype analyses, relaxation magnitude was quantified from the reduction in front pressure during early repeated contractions relative to the first contraction; preserved relaxation was defined as a ≥20% reduction and impaired relaxation as <20% reduction.

Five latency parameters were measured from the start of the defecation attempt: (1) relaxation latency, defined by the first decrease in front pressure while rear pressure continued to increase; (2) time until front pressure was ≤50% of rear pressure for at least 0.2 seconds; (3) time to maximum rectoanal pressure gradient (rear minus front pressure); (4) time until the front sensor recorded atmospheric pressure; and (5) time until the rear sensor recorded atmospheric pressure, indicating device expulsion. A sixth parameter, the EEW, was the interval between front-sensor and rear-sensor exposure to atmospheric pressure. If first relaxation or the front-to-rear pressure ratio ≤0.5 was not achieved within the 120-second observation period, the corresponding latency was right-censored at 120 seconds. A maximum favorable rectoanal pressure gradient could be determined in all participants. Front- and rear-sensor atmospheric-pressure endpoints not reached within 120 seconds were likewise treated as right-censored at 120 seconds. EEW was treated as missing if the device was not expelled.

### Statistical analysis

Data are reported as mean±SEM unless otherwise stated. Group comparisons used t-test or χ² test as appropriate. Repeated-contraction trajectories were evaluated by two-way ANOVA with group and contraction number as factors. For these descriptive trajectory plots, participants who completed evacuation before later contraction numbers were assigned zero for subsequent contractions. These zeros were retained intentionally because cessation of further contractions reflected completion of evacuation rather than randomly missing data. Thus, later points represent a composite of pressure reduction and completion of evacuation, whereas the early-contraction relaxation metric was used for mechanistic modeling.

Patients were also examined in prespecified or exploratory subgroups. Propulsive loading was classified by maximum rear pressure <100 versus ≥100 cmH₂O, using the prespecified cutoff from prior Fecobionics work.^12^ Evacuation duration was classified as <120 versus ≥120 seconds. Constipation score (<14 vs ≥14) and urge volume (<75 vs ≥75 mL) subgroup analyses were exploratory.

To determine the relative contributions of physiological and clinical factors to evacuation performance, multivariable linear regression was performed with natural-log-transformed defecation duration as the dependent variable. Five prespecified explanatory variables were included: anal relaxation, maximum rear pressure, constipation score, age, and urge volume. Predictors were standardized to mean 0 and SD 1, and heteroscedasticity-robust standard errors were used. Relative importance was quantified by Lindeman–Merenda–Gold (LMG/Shapley) decomposition of model R², which averages each predictor’s incremental contribution across all possible orders of entry. Partial R² values quantified unique contributions conditional on the remaining variables. A complementary logistic model used evacuation duration ≥120 seconds as the binary outcome with the same standardized predictors. Statistical significance was defined as 2-sided P<0.05. Analyses used Excel, SigmaStat, and Python-based statistical routines for the multivariable/LMG analyses.

## Results

### Participants and conventional testing

Forty-one patients and 19 healthy participants were recruited. One patient was excluded because the device was inverted after insertion, and 2 healthy participants were excluded because of a severely abnormal ARM push maneuver. The final cohort comprised 40 DD patients (30 women/10 men) and 17 HP (12 women/5 men), all of Chinese origin. Groups did not differ in age, sex, weight, height, or body mass index **(Table 1)**. Constipation scores were 13.2±0.8 in DD and 1.0±0.4 in HP. No serious adverse events occurred.

**Table 1.** Demographic and clinical data reported as mean±SEM, percentages, and numbers.

|  | **Healthy participants** | **Defecatory disorder** | **Statistics** |
|---|---|---|---|
| **Demographics** |  |  |  |
| Age (years) | 54.1±3.7 | 54.0±2.4 | >0.5 |
| Sex (F/M) ratio% | 12/5(71%/29%) | 30/10 (75%/25%) | >0.5 |
| Race | Asians 100% | Asians 100% | >0.5 |
| **Anthropometric measures** |  |  |  |
| Weight | 54.7±2.6 | 59.3±1.6 | >0.1 |
| Height | 1.61±0.03 | 1.61±0.01 | >0.5 |
| BMI (kg/m<sup>2</sup>) | 21.2±0.9 | 22.9±0.5 | >0.1 |
| **Anorectal manometry** |  |  |  |
| Mean resting anal pressure (mmHg) | 63.9±4.5 | 79.2±3.9 | <0.05 |
| Mean anal squeeze pressure (mmHg) | 200.4±20.4 | 182.3±8.8 | >0.2 |
| Mean push residual pressure (mmHg) | 51.0±5.7 | 62.5±3.9 | >0.1 |
| Mean push relaxation (%) | 27.5±5.7 | 18.3±2.4 | >0.05 |
| Endurance squeeze duration (s) | 18.2±2.9 | 7.3±1.2 | <0.001 |
| First sensation volume (mL) | 67.1±6.3 | 54.9±3.8 | >0.05 |
| Urge volume (mL) | 102.7±7.1 | 91.3±5.2 | >0.2 |
| Max tolerable volume (mL) | 148.5±9.0 | 139.9±8.3 | >0.5 |
| RAIR present? | Yes (16). Missing (1) | Yes (29), no (8), undefined (2), missing (1) | >0.1 |
| **Clinical data** |  |  |  |
| Constipation-related symptoms | n/a | Typical symptoms described by the patients were incomplete emptying, relief after defecation, long time on toilet, straining, digitate, no sensation of urge, pain, and fullness in lower abdomen. | n/a |
| Medicine | n/a | Various laxatives such as Metamusil, Lactulose and Agiolax: 25 | n/a |
| Defecography | n/a | Number of patients with defecography: 29<br>Normal defecography: 9<br>Rectocele (often anterior and small): 20<br>Mild findings: 4<br>Findings consistent with defecatory disorder such as anal narrowing, paradoxical contractions, lack of puborectalis relaxation, excessive descent, prolapse and intussusception: 14 | n/a |
| Transit study with Sitz markers | n/a | Findings consistent with normal colon transit: 12<br>Indicative of slow colon transit: 2 (One of these had other tests showing dyssynergia, one had normal anorectal assessment) | n/a |
| Other conditions/ findings/comorbidities | n/a | Hemorrhoids (primarily internal): 7<br>Diverticulosis/diverticula: 4<br>Benign rectal ulcer: 2<br>Urinary urgency/incontinence: 2<br>Anxious personality, renal impairment, hematuria, dysmenorrhea, gastritis, hyperthyroidism, cysts in pelvic organs, hypothyroidism, diabetes mellitus, prostate cancer and erosive esophagitis (1 for all) | n/a |

All DD patients showed at least one ARM abnormality, particularly during push maneuvers; some HP also had abnormal ARM measures. Sixteen HP successfully evacuated the BET (1 test had a balloon defect), whereas 21 of 40 DD patients (53%) evacuated within 2 minutes and 19 (47%) did not.

### Fecobionics evacuation and latency analysis

Fecobionics evacuation duration was 11.5±1.9 seconds in HP and 55.5±7.5 seconds in DD (P<0.001). All HP evacuated within 2 minutes. Twenty-eight DD patients evacuated within 2 minutes whereas the remaining 12 DD patients (30%) did not evacuate within 120 seconds. Maximum rear pressure during the first 10 contractions was similar in HP and DD (134.1±16.1 vs 141.0±9.6 cmH₂O; P>0.5). Maximum resistive loading was usually observed early in the attempt, whereas maximum propulsive loading tended to occur later. Representative tracings illustrate repeated contractions without effective relaxation, reverse loops, paradoxical pressure patterns, and low-pressure defecation **(Figures 2 and 3).**

**Figure 2.**
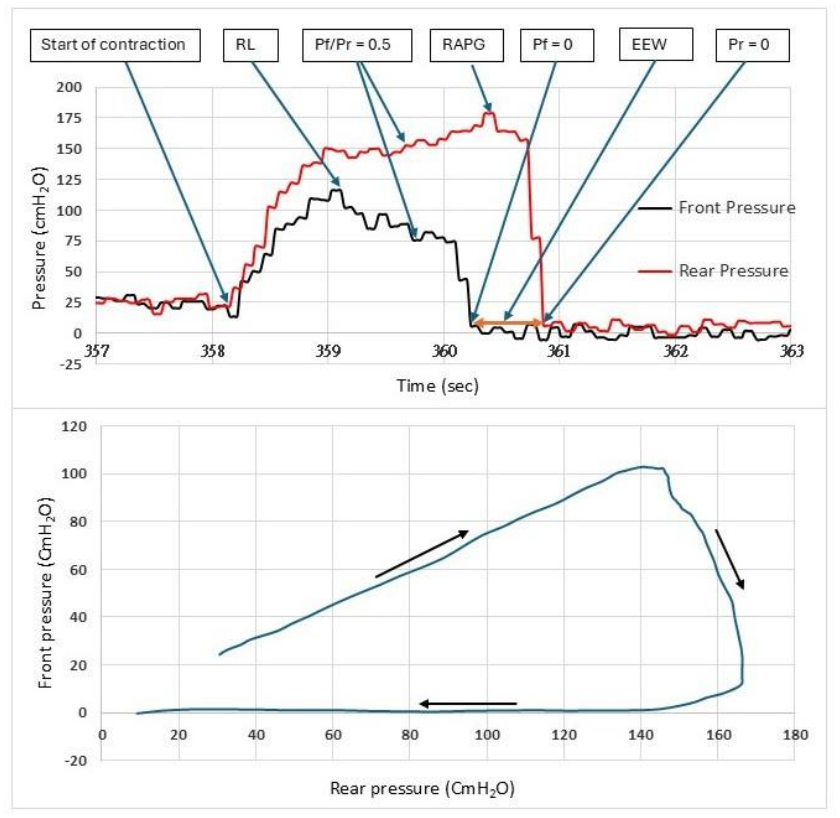
Representative evacuation pressure tracing from a healthy participant showing the six latency parameters used in the study.

**Figure 3.**
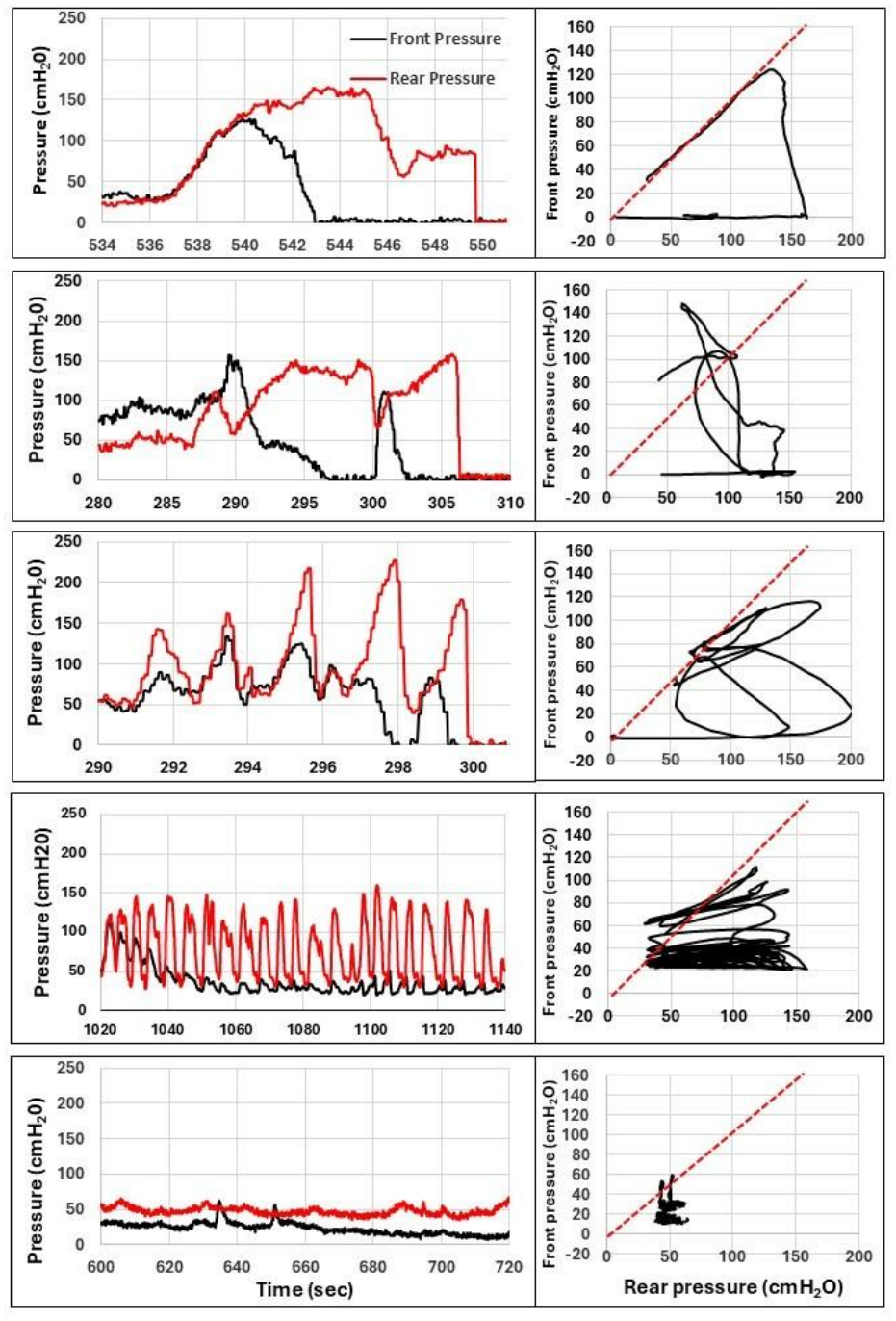
Pressure tracings during attempted evacuation from a healthy participant and four patients with defecatory disorder. Time-pressure and preload-afterload plots demonstrate heterogeneous pathophysiological patterns, including low-pressure defecation, repeated contractions with limited outlet relaxation, reverse loops, and paradoxical pressure responses.

All 5 latencies measured from defecation onset were longer in DD than in HP (Table 2). Relaxation latency averaged 2.2±0.4 seconds in HP and 29.6±6.8 seconds in DD (P<0.02). Time to a front/rear pressure ratio ≤0.5 was 4.4±0.9 versus 24.6±6.0 seconds (P<0.05), time to maximum rectoanal pressure gradient was 10.0±1.8 versus 33.8±5.0 seconds (P<0.01), time to front-sensor atmospheric pressure was 8.5±1.6 versus 50.4±7.8 seconds (P<0.001), and time to rear-sensor atmospheric pressure was 11.8±1.9 versus 55.5±7.5 seconds (P<0.001). EEW was 3.6±0.9 seconds in HP and 7.2±1.9 seconds in DD (P>0.1).

**Table 2.**
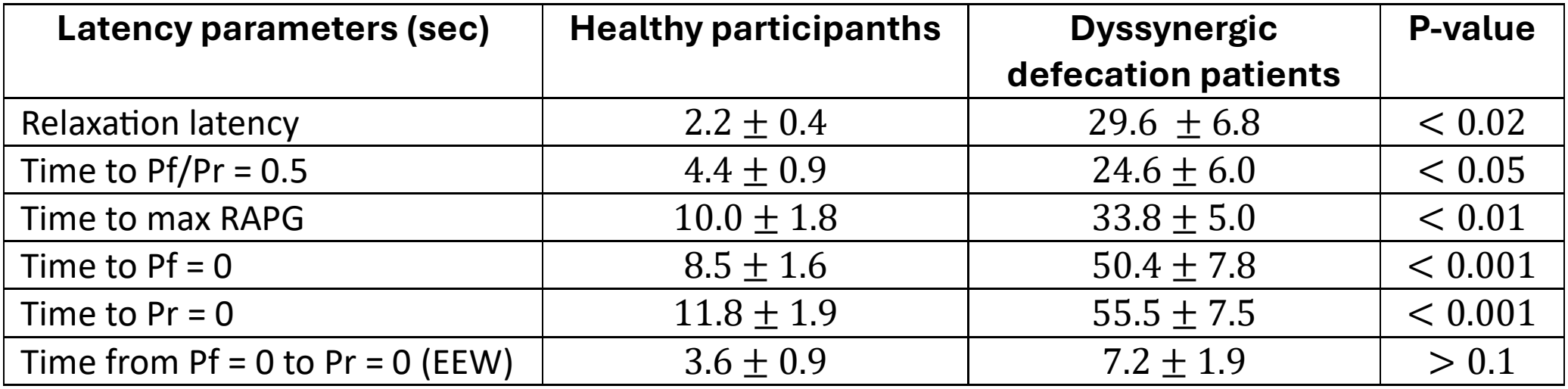
Latency parameters.

Within DD patients, most latency parameters were moderately to strongly correlated (r=0.65– 0.83); front- and rear-atmospheric-pressure latencies were highly correlated (r=0.98). EEW showed weaker relationships with the other latencies (approximately r=0.53). Associations between latency measures and constipation score were generally weak, with the largest correlations approximately r=0.30.

### Contraction-relaxation patterns and mechanistic phenotypes

HP required an average of 2.7±0.5 contractions, with no HP exceeding 6 contractions. DD patients averaged 8.1±1.3 contractions, and 9 patients exhibited more than 10 contractions. Indexed front-pressure trajectories differed between HP and DD (F=23.4, P<0.00001; **Figure 4).** Among DD patients, trajectories differed markedly between those evacuating in <120 seconds and those requiring ≥120 seconds (F=126.6, P<0.000001). Patients with maximum rear pressure <100 cmH₂O showed less outlet relaxation than those reaching ≥100 cmH₂O (F=24.6, P<0.000001). Constipation-score subgroups did not differ (F=0.24, P>0.5), whereas an exploratory split by urge volume (<75 vs ≥75 mL) showed different front-pressure trajectories (F=23.1, P<0.00001).

**Figure 4.**
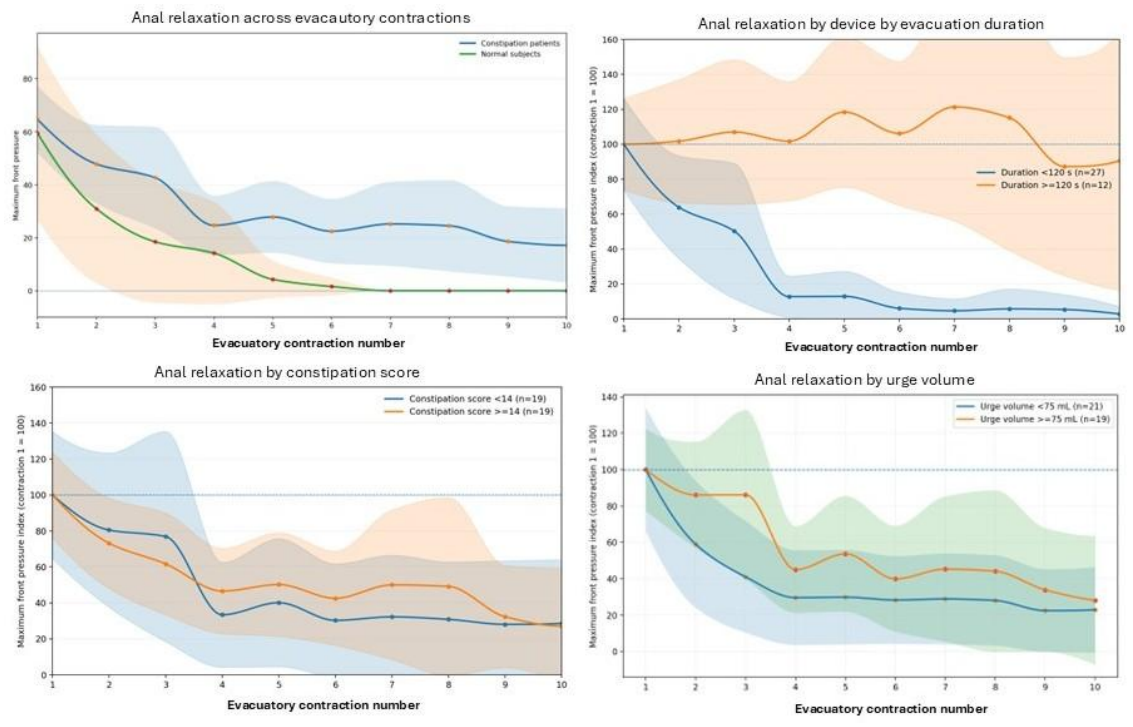
Anal relaxation diagrams. Upper left. Front pressure (mean and 95% confidence intervals) during up to ten evacuatory contractions in normal participants and dyssynergic defecation (DD) patients. Other diagrams. Indexed front-pressure trajectories across repeated defecatory contractions subgroup with respect to evacuation duration, constipation score and urge volume for patients. First contraction=100. Comparisons include DD patients evacuating in <120 versus ≥120 seconds; constipation score <14 versus ≥14; and urge volume <75 versus ≥75 mL. Zeros after successful completion of evacuation were retained as described in Methods.

Combining propulsion and relaxation yielded 4 mechanistic phenotypes **(Figure 5).** Patients with adequate propulsion and preserved relaxation had the shortest evacuation duration, whereas either abnormality prolonged evacuation and the combined low-propulsion/impaired-relaxation phenotype performed worse.

**Figure 5.**
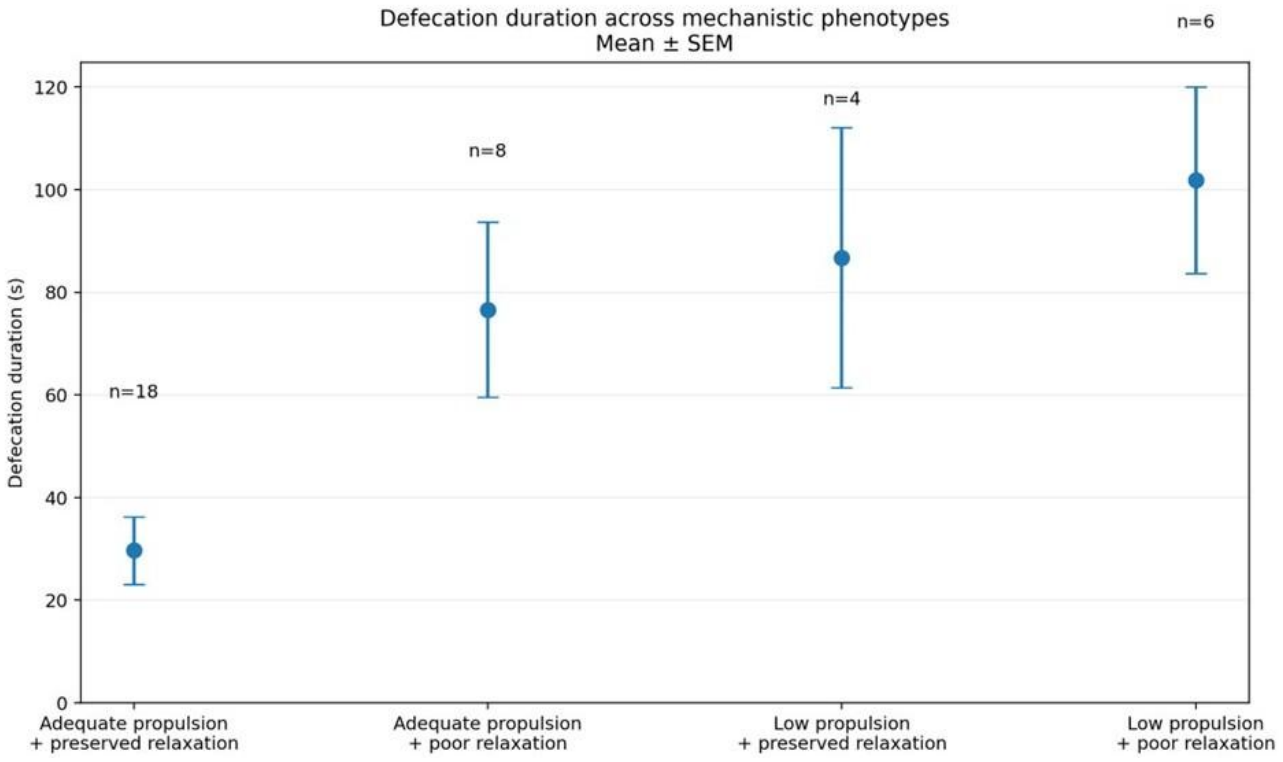
Defecation duration across four mechanistic phenotypes defined by propulsive loading (maximum rear pressure <100 versus ≥100 cmH₂O) and outlet relaxation (preserved versus impaired). Patients with adequate propulsion and preserved relaxation had the shortest evacuation duration, whereas the combined low-propulsion/impaired-relaxation phenotype performed worst. Four patients were not classified.

The 5-factor multivariable model explained 64.3% of the variance in log-transformed defecation duration. Anal relaxation accounted for 65.2% of model-explained variance and was the dominant factor; maximum rear pressure ranked second, whereas constipation score, age, and urge volume contributed substantially less **(Figure 6).** In the complementary ≥120-second logistic model, greater anal relaxation was associated with markedly lower odds of severe evacuation impairment (OR 0.088 per 1-SD increase; P<0.01). Rear pressure ranked second (OR 0.32 per 1-SD increase; P=0.062), and the exploratory model AUC was 0.924.

**Figure 6.**
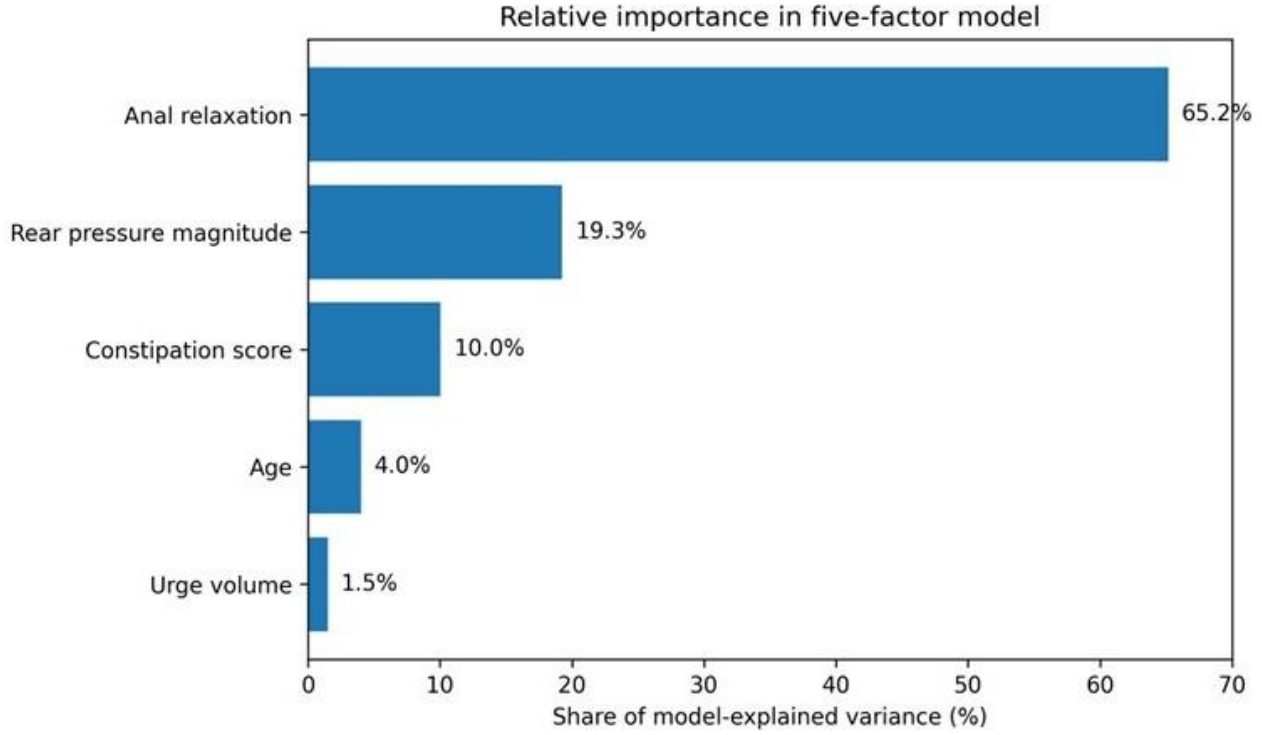
Relative importance of five prespecified factors in the multivariable model of log-transformed defecation duration. Anal relaxation accounted for approximately 65% of model-explained variance, followed by maximum rear pressure; constipation score, age, and urge

## Discussion

This study extends evaluation of defecatory disorders beyond static pressure measurements by examining both the magnitude and timing of pressure events during actual evacuation. Patients had substantially prolonged latencies to first outlet relaxation, establishment of a favorable front-to-rear pressure relationship, maximum rectoanal pressure gradient, and passage of the front and rear sensors to atmospheric pressure. Repeated-contraction analysis further demonstrated impaired progressive reduction of front pressure, particularly in patients requiring ≥120 seconds for evacuation. Low propulsive loading also impaired performance. When propulsion and relaxation were considered jointly, patients with preserved relaxation and adequate propulsion performed best, whereas those with both abnormalities performed worst. The multivariable analysis identified outlet relaxation as the dominant contributor to evacuation duration, with rear pressure magnitude ranking second.

### Anorectal physiology in context

Normal defecation requires coordinated generation of abdominal and rectal propulsive pressure together with timely reduction of anal outlet resistance. Classical descriptions of dyssynergic defecation distinguish patients who fail to generate adequate rectal pressure from those with incomplete or paradoxical anal contraction, and combinations of these abnormalities form the basis of the Rao classification.^1,13^ The London classification similarly recognizes inadequate propulsion and disordered rectoanal coordination.^2^ Our findings are consistent with this framework but add a temporal dimension during expulsion of a stool-like object.

The marked prolongation of relaxation latency is physiologically relevant because an evacuation attempt may fail not only when the outlet does not relax sufficiently, but also when relaxation occurs too late to be useful. The additional latency markers describe sequential stages from initiation of coordinated propulsion to passage through the anal canal. The very high correlation between front- and rear-sensor atmospheric-pressure latencies suggests that these late events largely reflect progression of device passage, whereas weaker associations involving EEW indicate that the final transit phase may contain information beyond total evacuation duration. Larger studies are needed to determine which latency markers provide the best discriminatory and treatment-response information.

Repeated defecatory efforts were also not physiologically equivalent. Healthy participants generally required few contractions and showed progressive reduction of outlet pressure. Patients often generated many more contractions, yet additional efforts did not necessarily result in effective relaxation. This may explain why some patients can generate substantial propulsive pressure but still fail to evacuate. Conventional manometric rectoanal pressure gradients can be negative in healthy participants and are influenced by posture and test conditions.^14–17^ Fecobionics may reduce some of these limitations by measuring propulsive and resistive loading during evacuation of a stool-like device.^3,5,18,19^

The 4 mechanistic phenotypes are particularly informative. Using the prespecified 100-cmH₂O rear-pressure cutoff, patients could be separated into adequate- and low-propulsion groups and then further by preserved or impaired relaxation. Either abnormality prolonged evacuation, and the combined defect was most severe. These findings support a 2-axis concept of defecatory dysfunction: one axis represents generation of propulsive loading and the other reduction of outlet resistance. The relative-importance model supports this interpretation and shows why symptom severity alone is unlikely to define the underlying evacuation mechanism.

### Clinical implications

These findings may ultimately help refine treatment phenotyping. Patients with preserved propulsion but impaired relaxation may be particularly suited to biofeedback emphasizing pelvic-floor relaxation and coordination, whereas low-propulsion patients may require greater emphasis on abdominal push mechanics and development of driving pressure. Patients with combined abnormalities may require both components to be addressed. Latency measures may also provide treatment targets: successful therapy could shorten the delay to outlet relaxation and establishment of a favorable pressure relationship rather than merely changing peak pressure values.

### Limitations

Several limitations should be acknowledged. This exploratory study included a modest sample, and some mechanistic subgroups were small; subgroup estimates and multivariable models therefore require external validation. The 100-cmH₂O rear-pressure cutoff was prespecified from prior Fecobionics work^12^ but requires independent validation. Some patients reached the 120-second observation limit, so evacuation duration was right-censored and continuous analyses should be interpreted accordingly.

Front pressure is an axial pressure measurement and does not directly measure sphincter muscle activation; the term “anal relaxation” therefore describes a functional reduction in outlet pressure rather than direct electromyographic relaxation. The repeated-contraction plots intentionally retained zeros after completed evacuation, making later points composite measures of pressure reduction and cessation of further defecatory effort. Finally, this was a single-center cohort of Chinese participants, and patients with mixed fecal incontinence and dyssynergia were excluded; both factors may limit generalizability.^7^ Fecobionics can also measure geometry and orientation, which were not analyzed here and may further distinguish sphincteric, puborectalis, and structural mechanisms.

### Conclusions

Defecatory dysfunction in this cohort was characterized by abnormalities in both the magnitude and timing of coordinated evacuation. Delayed and insufficient outlet relaxation emerged as the strongest determinant of prolonged evacuation, while inadequate propulsive loading represented an additional important mechanism. Combining these dimensions identified plausible phenotypes ranging from preserved mechanics to combined propulsion-relaxation failure. Latency analysis further showed that the temporal sequence of defecation contains mechanistic information not captured by pressure magnitude alone. These findings support dynamic, evacuation-based phenotyping and provide a rationale for larger prospective studies assessing diagnostic performance and response to targeted biofeedback therapy.

## Author contributions

HG conceived the study and obtained funding. NBG performed the data readings. HG drafted the manuscript, and NBG critically revised the manuscript. Both authors approved the final manuscript.

## Data availability

Data may be made available upon reasonable request to the corresponding author, subject to applicable ethical and institutional requirements.

